# Circulating angiopoietin-2 and thrombomodulin in acute pulmonary embolism: a cohort study

**DOI:** 10.64898/2026.12.05.26369742

**Authors:** Michael Marks-Hultström, Kazal Hawez, Amanda Marks-Hultström, Anders Larsson, Gerhard Wikström, Marie Jeansson

## Abstract

Pulmonary embolism (PE) is a potentially life-threatening condition often presenting with nonspecific symptoms including dyspnea, complicating diagnosis in the emergency department. While computed tomography pulmonary angiography remains the gold standard, circulating biomarkers may support early clinical decision-making and risk stratification. This study evaluated whether endothelial biomarkers thrombomodulin and angiopoietin-2 could distinguish PE from other causes of acute dyspnea.

We prospectively enrolled 196 patients presenting with dyspneic and suspected PE at Uppsala University Hospital (2019–2022). All patients underwent contrast-enhanced CT pulmonary angiography, confirming PE in 89 patients and excluding PE in 107. Plasma levels of thrombomodulin, angiopoietin-2, and angiopoietin-1 were measured by ELISA and analyzed in relation to clinical parameters and outcomes.

D-dimer levels were markedly higher in patients with confirmed PE. TM levels were elevated in PE patients compared with healthy controls, increased with disease severity, and correlated with NT-proBNP, while showing an inverse relationship with renal function. Angiopoietin-2 levels were elevated in both PE and non-PE patients but did not differ between risk groups. Thrombomodulin levels were associated with survival based on a ROC-derived cutoff.

Overall, thrombomodulin and angiopoietin-2 demonstrated limited diagnostic specificity for PE but endothelial injury and disease severity, supporting a role in prognostic risk stratification.

## Introduction

Pulmonary embolism (PE) is an acute and potentially life-threatening cardiovascular condition characterized by obstruction of the pulmonary circulation, most commonly due to thromboembolic events originating from the deep veins of the lower extremities. Clinically, PE often presents with nonspecific symptoms, most notably dyspnea, which poses a significant diagnostic challenge in emergency settings and makes rapid and accurate identification essential^1^. Beyond the immediate risk of hemodynamic instability and death, PE carries a substantial long-term disease burden, with survivors facing an increased likelihood of developing chronic thromboembolic pulmonary hypertension^2^ and persistent debilitating symptoms, including exertional dyspnea^3^. While computed tomography (CT) imaging, particularly contrast-enhanced CT pulmonary angiography, remains the diagnostic gold standard^1^, there is a growing need for complementary biochemical tools that can support early decision-making, stratify risk, and identify patients who may benefit from expedited imaging or therapeutic intervention.

Several circulating biomarkers have been investigated for their diagnostic and prognostic utility in PE. D-dimer, a fibrin degradation product, is widely used in clinical algorithms due to its high sensitivity for thrombotic processes^4^, although its specificity is limited by elevations in numerous non-thrombotic conditions. Inflammatory markers such as C-reactive protein (CRP) have also been shown to rise in PE^5^, reflecting systemic inflammation that may both contribute to and result from thrombus formation. In addition, cardiac-specific injury markers, including Troponin I, and markers of myocardial strain such as NT-pro-BNP have demonstrated value in identifying right ventricular overload, a key determinant of short-term prognosis^6,7^. Other biomarkers include copeptin, heart-type fatty acid–binding protein (H-FABP), fibrinogen, and various cytokines (e.g., IL-6)^8–10^, although their roles remain less clearly defined and lack uniform adoption into clinical practice. Despite these advances, biomarker interpretation remains challenging in heterogeneous emergency department populations, where comorbidities such as infection, heart failure, or malignancy can significantly alter baseline values^9^.

Other thromboinflammatory proteins may also be relevant in the context of PE. Recently, we reported that circulating thrombomodulin (TM) and angiopoietin-2 (ANGPT2) are closely correlated in critically ill COVID-19 patients and demonstrated that ANGPT2-mediated inhibition of TM contributes to coagulopathy in vivo^11^. In the present study, we sought to investigate plasma levels of TM and ANGPT2 in patients presenting with dyspnea and suspected PE in the emergency department at Uppsala University Hospital. By comparing patients with confirmed PE to those without, the study aimed to evaluate the diagnostic utility of these endothelial-related biomarkers in distinguishing PE from alternative causes of acute dyspnea.

## Results

### Clinical characteristics

A total of 196 patients were included between 2019-06-12 and 2022-07-06. Out of these 89 (45.4%) were confirmed to have PE and 107 (54.6%) were found to have no PE. The clinical characteristics are summarized in Table 1. The median age in the PE group was slightly higher, at 66 (52-76) years, compared to 64 (50-77) years in the no-PE group. Male sex was more prevalent among patients with PE (65.1%), suggesting a marginally older and male-dominant profile among confirmed PE cases. Among comorbidities, hypertension was common in both groups, affecting 36.0% of patients with PE and 31.8% of those without. Except for recent COVID-19 infection, no comorbidities were significantly different between groups.

**Table 1:** Clinical characteristics of the 196 patients included in the study with suspected PE.

|  | **No PE** (n=107) | **PE** (n=89) | ***P*-value** |
|---|---|---|---|
| Age | 64 (50-77) | 66 (52-76) | 0.356 |
| Female sex | 62 (57.9) | 40 (44.9) | 0.085 |
| **Comorbidities** |  |  |  |
| Recent COVID-19 | 14 (13.1) | 4 (4.5) | 0.047 |
| Hypertension | 34 (31.8) | 32 (36.0) | 0.548 |
| Atrial fibrillation | 10 (9.3) | 4 (4.5) | 0.267 |
| Cardiovascular disease | 21 (19.6) | 11 (12.4) | 0.181 |
| Heart failure | 15 (14.0) | 7 (7.9) | 0.256 |
| Kidney disease | 3 (2.8) | 3 (3.4) | 1 |
| Lung disease | 27 (25.2) | 17 (19.1) | 0.390 |
| Diabetes | 17 (15.9) | 10 (11.2) | 0.408 |
| Malignancy | 17 (15.9) | 20 (22.5) | 0.274 |
| Psychiatric disease | 2 (1.9) | 2 (2.2) | 1 |
| Neurological disease | 4 (3.7) | 1 (1.1) | 0.379 |
| Gastrointestinal disease | 2 (1.9) | 3 (3.4) | 0.660 |
| Thromboembolism | 13 (12.1) | 12 (13.5) | 0.832 |
| **Level of care** |  |  |  |
| Ward (%) | 53 (49.5) | 84 (94.4) | <0.001 |
| ICU (%) | 1 (0.9) | 0 (0.0) | 1 |
| Home (%) | 51 (47.7) | 5 (5.6) | <0.001 |
| Not known (%) | 2 (1.8) | 0 (0.0) | 0.502 |
| **Clinical parameters** |  |  |  |
| Saturation | 97 (95-100) | 96 (93-98) | 0.007 |
| Supplemental oxygen (%) | 19 (17.8) | 20 (22.5) | 0.474 |
| Respiratory rate | 18 (16-22) | 20 (17-24) | 0.609 |
| Systolic blood pressure | 136 (122-155) | 135 (120-) | 0.231 |
| Diastolic Blood Pressure | 82 (74-93) | 84 (74-91) | 0.686 |
| TTE (%) | 23 (21.5) | 57 (64.0) | <0.001 |
| Thrombolysis (%) | 0 (0.0) | 20 (22.5) | <0.001 |
| **Mortality** |  |  |  |
| 30-day mortality | 0 (0) | 6 (6.7) | 0.030 |
| 365-day mortality | 6 (5.6) | 19 (21.3) | 0.012 |

Data is presented as median (IQR) for continuous data and n (%) for categorical data. Student’s t-test was used for statistical comparisons of continuous data (age) and Fisher’s exact test for categorical data. TTE – transthoracic echocardiogram

The emergency room vital parameters for patients with and without PE in this study cohort were largely similar, indicating minimal differences in initial clinical presentation between the groups (Table 1). Oxygen saturation was slightly lower in PE patients, 95.4 (94.4-96.2) compared to non-PE patients, 96.8 (96.1-97.2), *P* = 0.009), although this difference is relatively small. The need for supplemental oxygen was also comparable, with 22.5% of PE patients and 17.8% of non-PE patients receiving oxygen therapy (*P* = 0.481), and the average amount of supplemental oxygen was similar between groups. Respiratory rate, an important indicator of respiratory distress, showed no difference between groups, 20.4 (18.7-20.9) and 20.0 (18.2-20.2) for PE and no PE groups, respectively. Both systolic and diastolic blood pressure were similar between groups, further suggesting that PE patients did not exhibit drastically different vital signs compared to dyspneic patients without PE.

In this cohort of patients with suspected pulmonary embolism (PE), coagulation markers show significant differences between patients with confirmed PE and those without. Fibrin D-dimer levels were markedly higher in the PE group, 5.7 (2.1-14.7) compared to the no-PE group, 1.0 (0.4-1.9), *P* < 0.0001 (Figure 1A). Elevated D-dimer levels are consistent with the thrombotic activity expected in PE.

**Figure 1.**
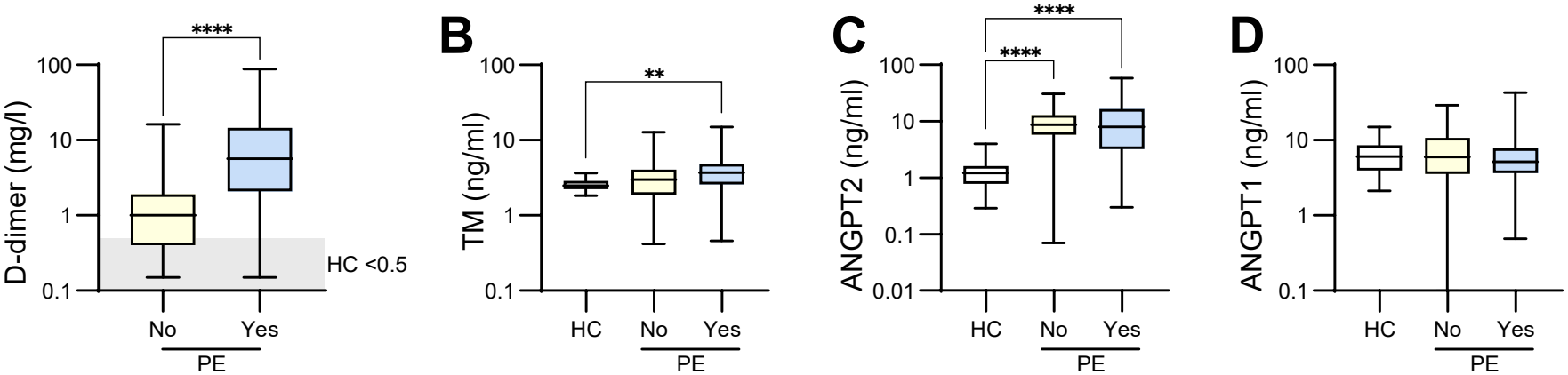
Comparisons of biomarkers in PE, no-PE, and healthy controls. Boxplots showing median and IQR for plasma levels of (**A**) D-dimer, (**B**) TM, (**C**) ANGPT2, and (**D**) ANGPT1 in patients with PE (blue), no-PE (yellow), and healthy controls (HC, white). The y-axis is shown on a logarithmic scale. The upper reference limit for D-dimer is indicated at 0.5 mg/ml. \*\**P* < 0.01 and \*\*\*\**P* < 0.0001. Statistical significance was assessed using Students t-test (A) and lognormal Brown-Forsythe and Welsh ANOVA followed by Dunnet’s T3 multiple comparison test (B-C).

### Plasma levels of TM, ANGPT2, and ANGPT1

Measurement of plasma concentration of TM showed a significant increase in PE patients compared to healthy controls (*P* = 0.004) (Figure 1B). In contrast, both PE and no-PE groups had significantly increased plasma levels of ANGPT2 (*P* < 0.0001) compared to healthy controls (Figure 1C), while ANGPT1 was unaffected (Figure 1D).

We next examined whether disease severity influenced plasma levels of TM, ANGPT2, and ANGPT1 by comparing patients who were discharged home with those who required hospital admission. D-dimer levels were markedly higher in admitted patients in both the PE and no-PE groups (*P* < 0.0001), with the highest levels observed in patients with PE (*P* < 0.0001) (Figure 2A). TM concentrations were also elevated in admitted PE patients compared with healthy controls and no-PE patients who were discharged home (Figure 2B). In contrast, ANGPT2 levels were significantly increased in all patient groups, except the few discharged PE patients, regardless of PE status, when compared with healthy controls (Figure 2C), whereas ANGPT1 levels remained unchanged (Figure 2D). No sex-related differences in TM, ANGPT2, or ANGPT1 were observed in any group (Figure 3).

**Figure 2.**
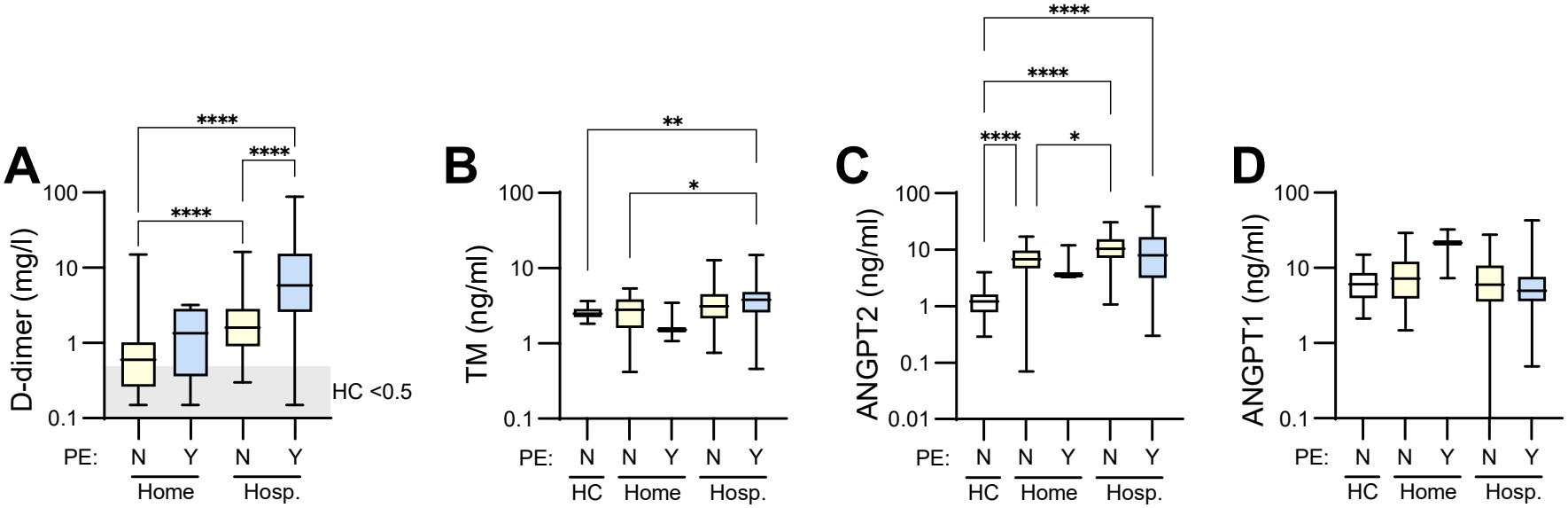
Comparisons of biomarkers in PE, no-PE, and healthy controls stratified for hospital admission or discharge home. Boxplots showing median and IQR for plasma levels of (**A**) D-dimer, (**B**) TM, (**C**) ANGPT2, and (**D**) ANGPT1 in patients with PE (blue), no-PE (yellow), and healthy controls (HC, white). The y-axis is shown on a logarithmic scale. The upper reference limit for D-dimer is indicated at 0.5 mg/ml. \**P* < 0.05, \*\**P* < 0.01, and \*\*\*\**P* < 0.0001. Statistical significance was assessed using Students t-test (A) and lognormal Brown-Forsythe and Welsh ANOVA followed by Dunnet’s T3 multiple comparison test (B-C).

**Figure 3.**
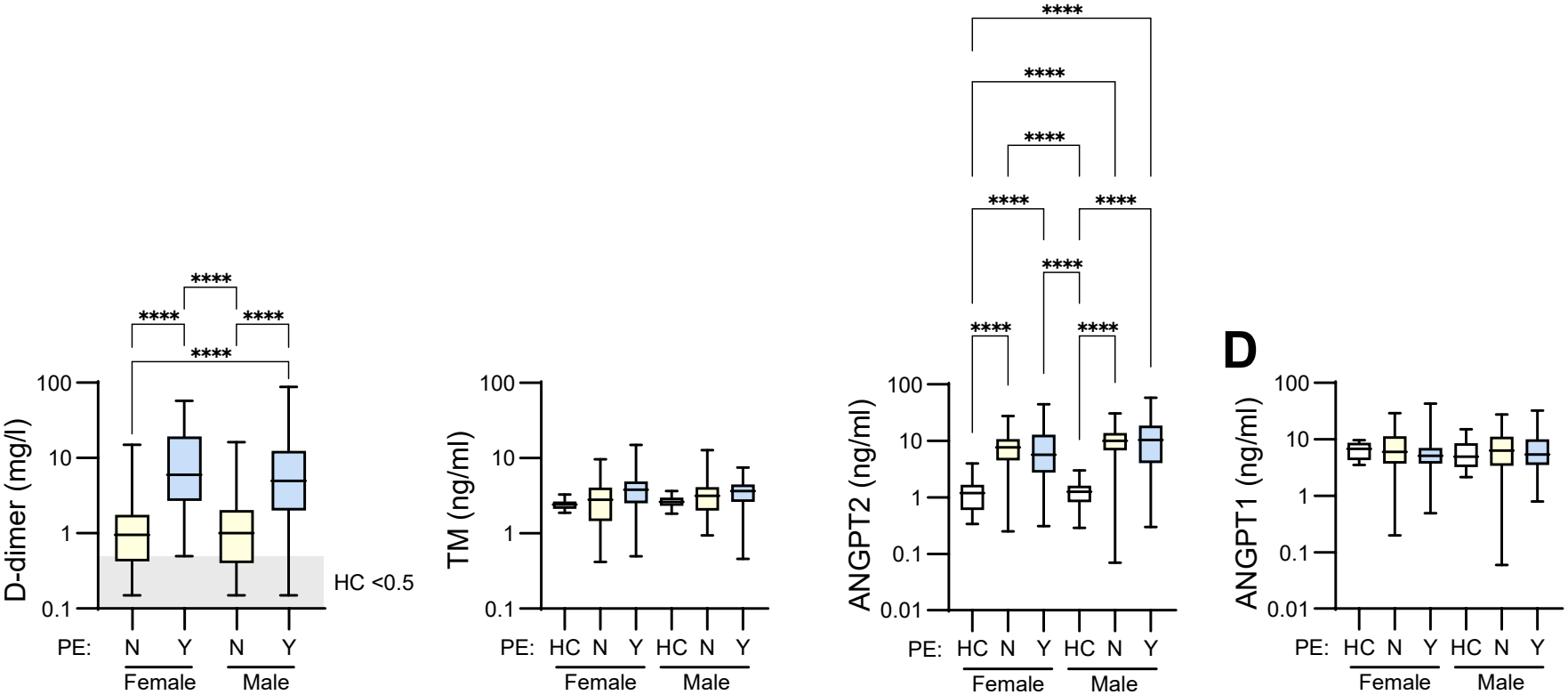
Comparisons of biomarkers in PE, no-PE, and healthy controls stratified for sex. Boxplots showing median and IQR for plasma levels of (**A**) D-dimer, (**B**) TM, (**C**) ANGPT2, and (**D**) ANGPT1 in patients with PE (blue), no-PE (yellow), and healthy controls (HC, white). The y-axis is shown on a logarithmic scale. The upper reference limit for D-dimer is indicated at 0.5 mg/ml. \**P* < 0.05, \*\**P* < 0.01, and \*\*\*\**P* < 0.0001. Statistical significance was assessed using Student’s t-test (A) and lognormal Brown-Forsythe and Welsh ANOVA followed by Dunnet’s T3 multiple comparison test (B-C).

### Relationship of fibrin D-dimer, TM, and ANGPT2 with inflammation and organ function

Clinical parameters, including leukocyte count, CRP, cardiac strain (NT-proBNP), kidney function (eGFR), and age, were analyzed for associations with fibrin D-dimer, TM, and ANGPT2 using Pearson correlation (Figure 4). As expected, leukocyte count showed a strong correlation with CRP (P < 0.0001, r = 0.3679). TM correlated significantly with CRP but not with leukocyte count, in contrast to fibrin D-dimer and ANGPT2, which both correlated with leukocyte count. Unlike fibrin D-dimer, both TM and ANGPT2 were associated with cardiac strain as measured by NT-proBNP, whereas TM showed an inverse correlation with kidney function assessed by eGFR. Fibrin D-dimer, TM, and ANGPT2 were all significantly correlated with age.

**Figure 4.**
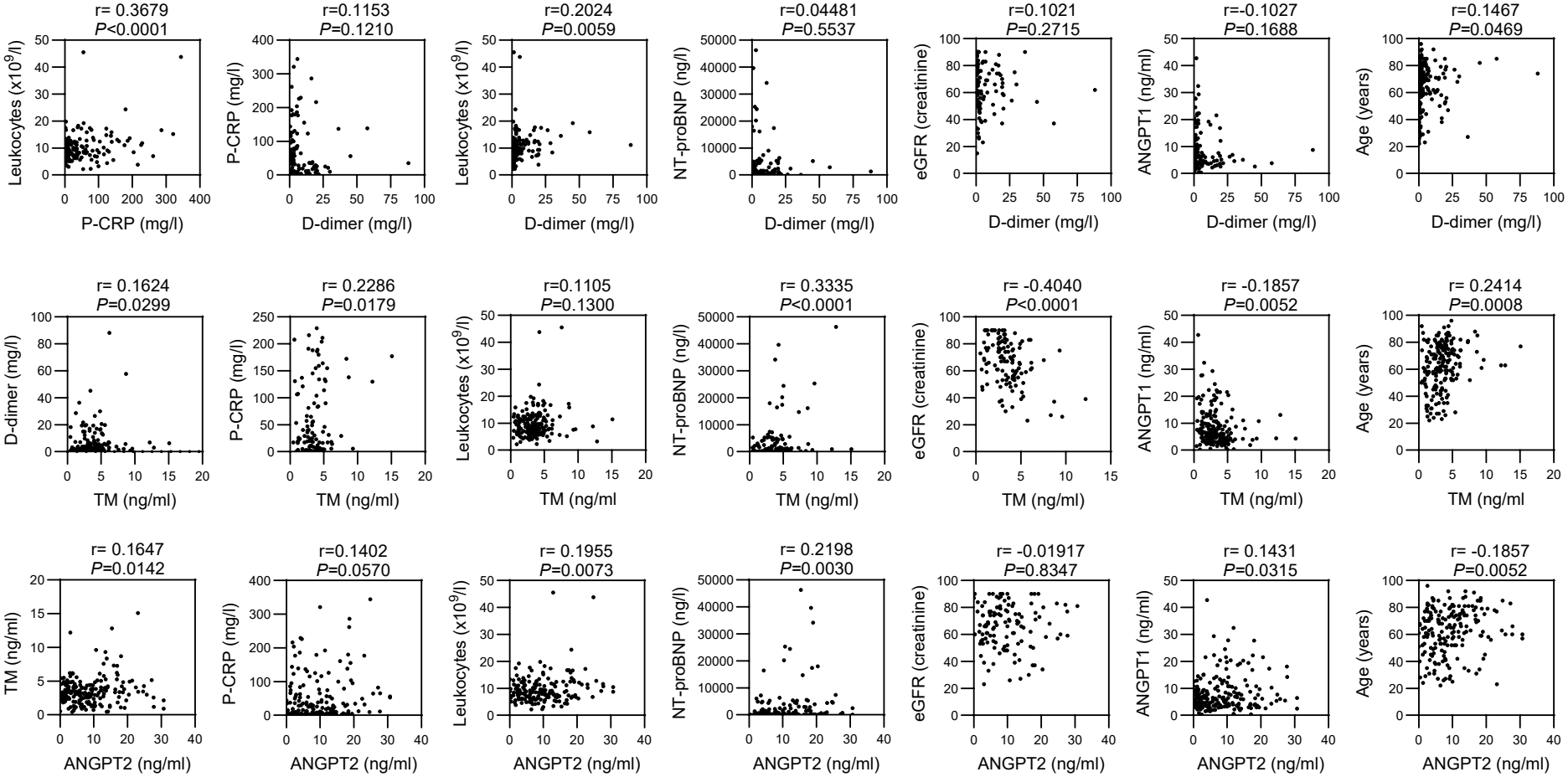
Association between variables. Pearson correlation coefficients were calculated to assess associations between D-dimer, TM, ANGPT2 and clinical variables including CRP, leukocytes, NT-proBNP, eGFR, and age. *P* value and r are indicated in each graph.

### TM and ANGPT2 levels in relation to comorbidities

To investigate whether specific comorbidities influenced plasma levels of TM and ANGPT2, patients with and without PE were stratified for comorbidities, PE, no-PE, according to the number of comorbidities (< 3 vs ≥ 3) (Figure 5). No significant differences in TM levels were observed between the groups. In contrast, ANGPT2 levels were significantly increased across most groups, except in those with very small sample sizes, including kidney disease (PE, n = 2), psychiatric disease (no-PE, n = 2; PE, n = 2), neurological disease (PE, n = 1), and gastrointestinal disease (no-PE, n = 2; PE, n = 2).

**Figure 5.**
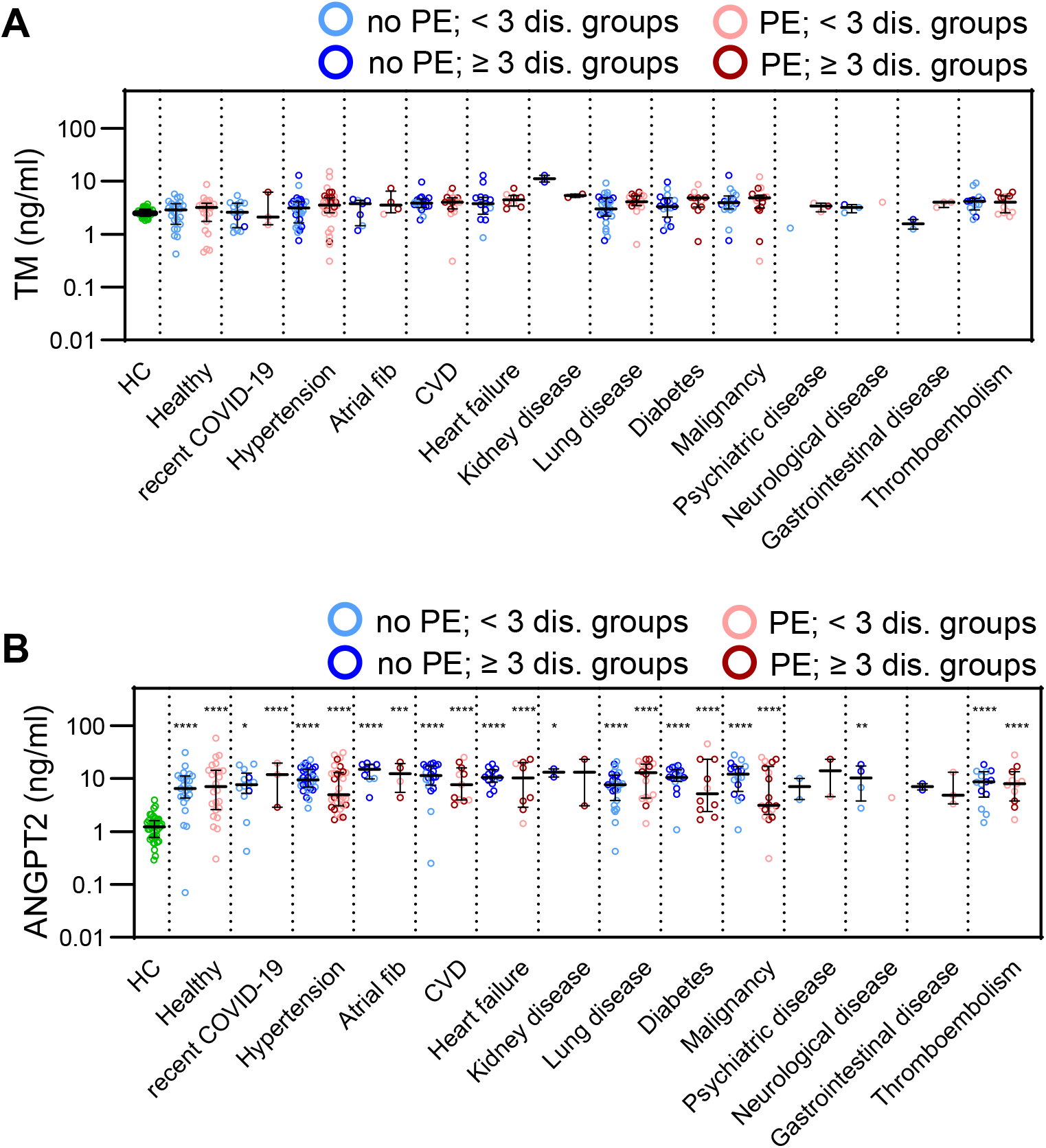
Comorbidities and plasma levels of TM and ANGPT2. PE and no-PE patients were visualized for different comorbidities, healthy controls, and cohort patients that did not have comorbidities (healthy). Circles represent participants with no-PE (< 3 comorbidities/light blue; ≥ 3 comorbidities/dark blue) and PE (< 3 comorbidities/pink; ≥ 3 comorbidities/red) for (**A**) TM and (**B**) ANGPT2. The y-axis is shown on a logarithmic scale. \**P* < 0.05, \*\**P* < 0.01, \*\*\**P* < 0.001, and \*\*\*\**P* < 0.0001. Statistical significance was assessed using lognormal Brown-Forsythe and Welsh ANOVA followed by Dunnet’s T3 multiple comparison test. Significance indicate comparison with HC as no others were found.

### TM and ANGPT2 levels and risk stratification

Regarding risk stratification, 36 patients were classified as intermediate-high or high risk according to the PESI score, whereas 20 patients were classified as intermediate-high or high risk according to the ESC guidelines. Notably, only seven patients were identified as intermediate-high or high risk by both PESI and ESC criteria. TM levels were significantly increased in PESI classes III and V compared with PESI class I. In addition, TM levels were significantly higher in PESI class V compared with PESI class II (Figure 6A). ANGPT2 levels did not differ between PECI classes (Figure 6A). According to ESC risk stratification, TM levels were significantly elevated in the ESC low–intermediate risk group compared with the ESC low-risk group (Figure 6B), whereas ANGPT2 levels did not differ between ESC risk categories.

**Figure 6.**
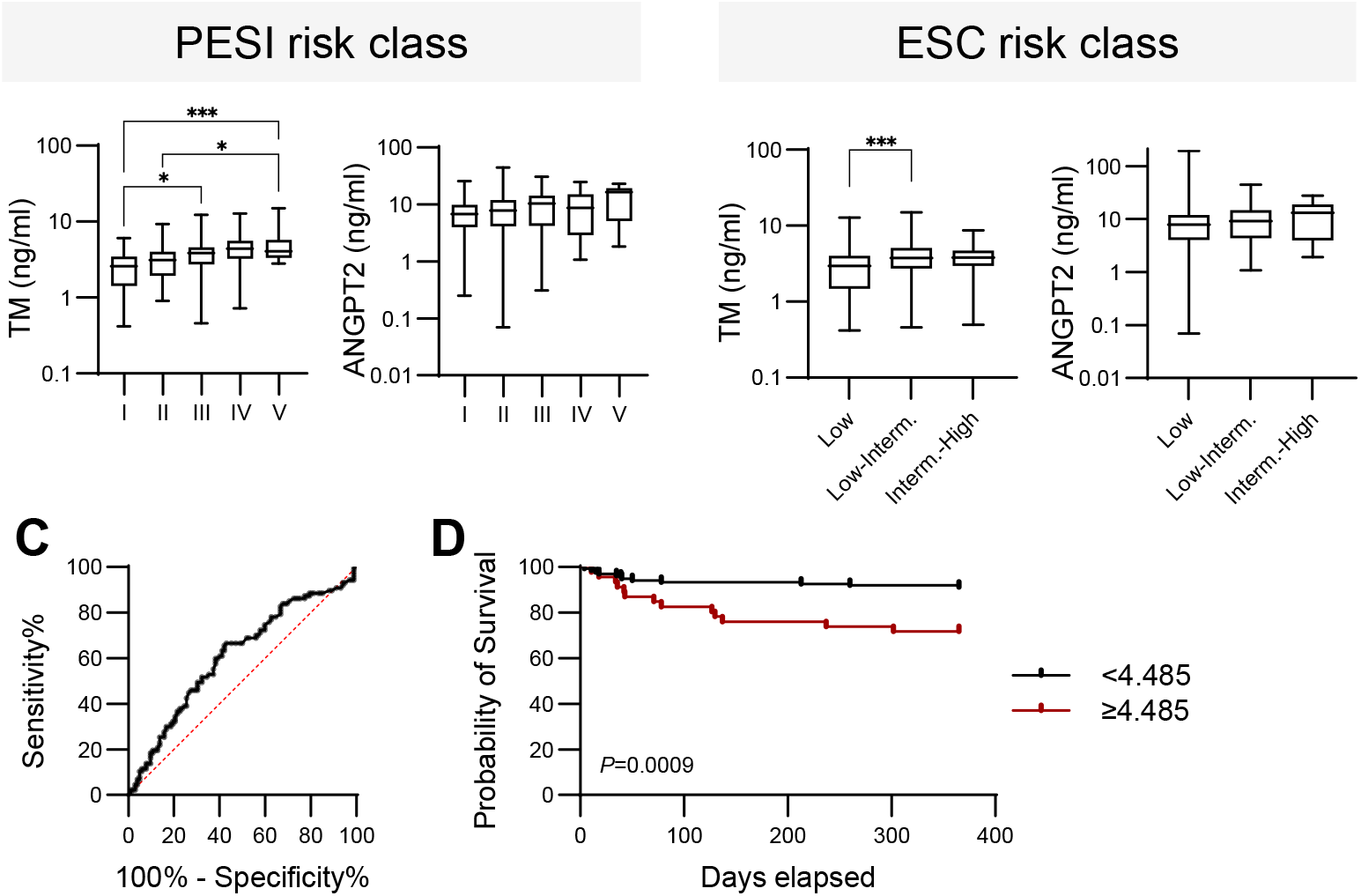
Risk class and survival evaluation based on TM and ANGPT2. Boxplots showing median and IQR for plasma levels of TM and ANGPT2 in the different risk classes by (**A**) PESI and (**B**) ESC. The y-axis is shown on a logarithmic scale. Statistical significance was assessed using lognormal Brown-Forsythe and Welsh ANOVA followed by Dunnet’s T3 multiple comparison test. \**P* < 0.05 and \*\*\**P* < 0.001. (**C**) Area under the ROC curve for TM to determine cut-off for survival probability. ANGPT2 did not yield a significant increase in area. (**D**) Survival probability with the established cut-off of 4.485 ng/ml for TM.

### Prediction of survival by TM

ROC curve analysis for TM was performed to determine an optimal cutoff value for survival analysis, which was identified as 4.485 ng/ml. ROC analysis for ANGPT2 did not demonstrate a significant change in the area under the curve. Using the determined TM cut-off, a significant association with survival was observed for patients with a TM level below 4.485 ng/ml (*P* = 0.0009).

## Discussion

In this emergency department cohort of dyspneic patients undergoing CT pulmonary angiography, fibrin D-dimer clearly differentiated confirmed PE from non-PE causes of dyspnea, whereas the endothelial markers TM and ANGPT2 primarily reflected disease severity and end-organ stress rather than PE diagnosis per se. These findings align with contemporary guideline concepts that PE evaluation in heterogeneous emergency department populations benefits from combining imaging and clinical probability with biomarkers that have complementary strengths and limitations^1^.

The marked D-dimer elevation in confirmed PE is consistent with the established role of D-dimer assays as highly sensitive tools for excluding PE in appropriately selected low–intermediate pretest probability patients^12^. Notably, in our cohort D-dimer was also substantially higher among admitted patients even without PE, which is consistent with the known behavior of D-dimer as a global marker of activated coagulation/fibrinolysis that rises with acute illness severity and many non-thrombotic conditions^12^.

TM shedding into plasma is widely interpreted as a marker of endothelial injury, and elevated soluble TM has repeatedly been associated with worse outcomes in critical illness phenotypes such as ARDS^13,14^. In our cohort, TM was higher in PE than healthy controls, rose with clinical severity (hospital admission; higher PESI classes), correlated with NT-proBNP (cardiac strain), and inversely correlated with eGFR, consistent with a pathobiology of endothelial injury coupled to cardio-renal stress.

Importantly, published data on soluble TM in acute PE is not uniform. Yin *et al* reported decreased plasma TM in patients with pulmonary thromboembolism compared with controls^15^. In a venous thromboembolism cohort, Sane *et al* also described lower soluble TM during the acute phase compared with follow up 7 months later^16^. Differences between those studies and our findings may reflect (i) timing of sampling relative to symptom onset and thrombus evolution, (ii) patient selection (PE vs broader venous thromboembolism; hospitalized vs ED; differing comorbidity burdens), and (iii) assay/platform differences and preanalytical factors. A further consideration supported by external data is renal handling: soluble TM levels increase with worsening chronic kidney disease and correlate with disease severity, which is consistent with our observed inverse correlation between TM and eGFR^17^. Thus, in an emergency department dyspnea cohort where kidney dysfunction and systemic illness are common, TM may behave as an endothelial–organ dysfunction marker more than a PE-specific marker.

In line with this, our finding that TM increased in PESI III and V, and differed between ESC low and low–intermediate groups, support the hypothesis that TM reflects clinically meaningful gradients of physiologic stress. Furthermore, our ROC-derived TM cutoff (4.485 ng/ml) significantly predicted survival in patients below this cut-off. This is compatible with broader critical illness literature in which soluble TM often performs as a prognostic endothelial injury marker^13^.

A key observation in our data is that ANGPT2 was elevated in both PE and no-PE dyspneic patients compared with healthy controls, suggesting that endothelial activation/vascular permeability signaling is prevalent across acute dyspnea etiologies (e.g., infection, heart failure, inflammatory lung disease), which likely reduces ANGPT2 specificity for PE diagnosis in an undifferentiated emergency department population. This interpretation fits broader literature showing ANGPT2 is elevated in multiple acute systemic and cardiopulmonary syndromes and is often more prognostic than diagnostic^11,14,18^. In contrast, more selected PE cohort have shown a closer relationship between ANGPT2 and PE severity. Newman et al. found ANGPT2 correlated with PE severity metrics, right ventricular dysfunction, and intensive care unit admission^19^. More recently, Huang et al. similarly reported ANGPT2 as a promising biomarker for adverse outcomes in acute PE^20^, however, it should be noted that PE patients were compared to healthy controls and not other dyspneic patients. Our results for ANGPT2 show no clear separation by risk category. Taken together, this pattern supports the concept that ANGPT2 may track global physiologic stress and endothelial dysfunction, and that its apparent “PE severity” association can depend strongly on the comparator group (healthy controls vs dyspneic non-PE patients) and cohort composition^19,20^.

Our correlation analyses suggest distinct biological associations: leukocyte count aligned strongly with CRP, an expected inflammatory coupling, whereas TM correlated with CRP but not leukocytes, and both TM and ANGPT2 associated with NT-proBNP. This fits a model where TM and ANGPT2 are closer to endothelial activation and hemodynamic/organ stress. Consistent with the broader PE literature, NT-proBNP is a validated prognostic biomarker reflecting right-ventricular strain and is recommended/used for risk stratification frameworks in acute PE^1,6^. Likewise, CRP has been associated with right-ventricular dysfunction and longer-term outcomes in acute PE in prior clinical studies^21^.

We observed that relatively few patients were simultaneously classified as higher risk by both PESI and ESC schemes. This is conceptually consistent with prior work showing that ESC models and PESI-based approaches capture overlapping but not identical dimensions of risk (clinical variables vs. incorporation of RV dysfunction and biomarkers), and that adding biomarkers/imaging can provide incremental prognostic information beyond clinical scores alone in normotensive PE^1,22^.

By enrolling dyspneic ED patients with high suspicion of PE undergoing standardized CT imaging, this study addresses a key clinical question: can endothelial biomarkers distinguish PE from common mimics at presentation? The findings suggest that ANGPT2, and to a lesser extent TM, has limited diagnostic discrimination compared with symptomatic non-PE conditions. However, these markers may still hold value as indicators of disease severity or prognosis, potentially complementing established right-ventricular strain markers (e.g., NT-proBNP) and clinical scoring systems. This pattern, greater prognostic than diagnostic utility, aligns with broader trends in PE biomarker research, where many candidates contribute mainly to risk stratification rather than rule-in diagnosis.

Several limitations should be considered. Because all patients were investigated for suspected PE, healthy controls were not included, which may limit generalizability to populations without dyspnea or similar symptoms. The low number of early deaths precluded detailed analysis of 30-day mortality and PE-related deaths. Differences in clinical management, particularly admission rates, also resulted in unequal follow-up sampling, preventing assessment of biomarker time profiles. Finally, as a single-center study, the findings may not fully represent other healthcare settings or patient populations. Despite these limitations, the study offers useful insights into the potential diagnostic and clinical roles of biomarkers in a realistic emergency department cohort.

## Methods

### Study Design and Patients

This study included patients presenting with dyspnea who were selected for radiological examination with a primary suspicion of pulmonary embolism (PE) at the emergency department (ED) of Uppsala University Hospital in Uppsala, Sweden. The inclusion period extended from June 12, 2019, to July 6, 2022 with a total of 196 patients included. The protocol was approved by the Swedish Ethical Review Authority (initial approval 2018/334, with a revision 2021-00698). All patients provided written informed consent prior to inclusion. The study was performed in accordance with the Helsinki declaration and its revisions.

For diagnostic confirmation of PE, all included patients underwent contrast-enhanced computed tomography (CT) as part of routine clinical evaluation. Contrast-enhanced CT pulmonary angiography is the current gold standard for identifying pulmonary emboli, providing high sensitivity and specificity through direct visualization of intrapulmonary thrombi. Its standardized use ensured consistent diagnostic accuracy across the cohort and minimized variability, enabling reliable classification of patients into PE and non-PE groups for subsequent analyses. Patient risk stratification was performed using the Pulmonary Embolism Severity Index (PESI)^23^, which has demonstrated strong validity^24^ and is recommended in the ESC 2019 Guidelines for Pulmonary Embolism^1^. Clinical data were recorded prospectively, including medical history, medications, physiological data, and date of death.

### Blood Examinations

Blood samples were obtained as part of routine clinical care upon each patient’s arrival to the emergency department. These samples included standard biomarkers assessing coagulation status, inflammation, cardiac strain, and other biochemical parameters relevant to the evaluation of suspected PE. All routine laboratory analyses were performed at the hospital’s clinical chemistry department. In addition to the clinical samples, supplementary blood samples were collected specifically for research purposes. These were processed and stored as whole blood or plasma at –80 °C until analysis. Healthy control plasma was obtained, with informed consent, from forty consecutive adult blood donors (43% female; median age 43 years [IQR 37–49]) visiting the Blood Central at Uppsala University Hospital on 23 June 2020. Plasma concentrations of ANGPT2 (DANG20), ANGPT1 (DANG10), and THBD (DTHB0) were quantified by ELISA, using kits from R&D Systems.

### Statistics

Data are presented as n (%) for categorical variables and as median with interquartile range (IQR) for continuous variables. Statistical analyses were performed in GraphPad Prism version 10 (GraphPad Software Inc.). Group comparisons were conducted using Student’s t-test (for two groups) or lognormal Brown-Forsythe and Welsh ANOVA followed by Dunnet’s T3 multiple comparison test (more than two groups) Pearson correlation coefficients were calculated to assess associations between variables. Receiver Operating Characteristic (ROC) curves were used to determine optimal cutoffs for survival analyses. Survival probability curves were generated to compare survival probabilities between groups, and differences were assessed using the log-rank test. A *P*-value < 0.05 was considered statistically significant.

## Data Availability

All data produced in the present study are available upon reasonable request to the authors

## Acknowledgement

The authors thank the research nurses at the Department of Medicine and all the healthcare personnel at the Emergency Department at Uppsala University Hospital for help with patient inclusion and data collection.

## Author contributions

Planning and design: MMH, KH, GW, MJ. Data collection: KH, MMH, MJ. Experimental procedures: AMH, AL, MJ. Statistical analysis: MMH, MJ. Draft writing: MJ. Editing manuscript: All authors. Approving final draft: All authors.

## Data availability

The authors declare that all supporting data are available within the article. Individual level patient data can be made available on reasonable request.

